# Access to the Social Safety Net and Mental Health Among Immigrants in the United States

**DOI:** 10.64898/2026.12.16.26370645

**Authors:** L. Ansley Hobbs, Mustafa Hussein

## Abstract

The healthy immigrant effect (HIE) is a well-known observation in the migration and health literature whereby immigrants often arrive in the US and other host countries in a better state of health than the native-born population. While the HIE appears robust for physical health, the literature is less consistent on whether it extends to mental health outcomes, particularly given the heterogeneity by country of origin, time of migration, and legal status. This study seeks to assess 1) whether immigrants have a mental health ‘advantage,’ relative to the US-born population; and 2) how access to US social safety-net benefits, specifically Medicaid, SNAP, and cash assistance, contributes to the immigrant-US-born gap in mental health status. We measure mental health in terms of severe psychological distress (SPD) using Kessler’s 6-item scale (K6 score ≥13) among adults in the National Health Interview Survey, 2000-2018. We find evidence of a persistent HIE, with non-citizens having 34% lower SPD rates relative to the US-born; however, as they live longer in the US, non-citizens’ SPD levels slowly converge towards the US-born. In fact, SPD levels among naturalized and US-born citizens are indistinguishable. Further, our adjusted models suggest that non-citizens are 79% and 63% less likely to receive Medicaid and SNAP, respectively. We estimate that lower access accounts for sizable shares of their relative SPD levels and might partly explain the erosion of their mental health capital as they live longer in the US.

## 1. Background

The United States (US) hosts one of the largest and most diverse populations of immigrants in the world, with close to 20 percent of all global migrants residing in the country (Batalova, 2024). Immigrants to the US are largely responsible for the growing population and labor force, accounting for 65 percent of the total population increase between 2021 and 2022 (Batalova, 2024). From 1970 to 2025, the percentage of foreign-born adults residing in the US has grown from 4.7 percent to 15.4 percent (Kramer & Passel, 2025). While many immigrants make regular contributions to the US tax system through government-issued social security and individual taxpayer identification numbers, many still cannot access the benefits they pay into due to the immigration policy regimes under which they arrived and live (Davis et al., 2024). Disparities in social safety net access may have compounding health effects over time, both physically and mentally.

### 1.1 US Immigrants & the Healthy Immigrant Effect

The healthy immigrant effect (HIE) is a well-known observation in the migration and health literature, whereby immigrants often arrive in the US and other host countries in a better state of health than the US-born population (Acevedo-Garcia et al., 2010; Aldridge et al., 2018; Bostean, 2013; Corlin et al., 2014; Elshahat et al., 2022; Kennedy et al., 2006; Vang et al., 2017). While it has been asserted that the HIE erodes over time as immigrants live longer in the US (Acevedo-Garcia et al., 2010; Ichou & Wallace, 2019; Kennedy et al., 2006), recent research has demonstrated a persistent survival advantage for immigrants over the US-born population, even as health declines (Aldridge et al., 2018; Zheng & Yu, 2022). This persistence may be explained by continued resilience among immigrants, partly through availing resources in their host communities to sustain their overall well-being (Oh et al., 2015). Family and community support further protects immigrants’ health, particularly among disadvantaged subgroups, like undocumented immigrants (Bacong & Sohn, 2020). While the HIE appears robust for physical health, the literature is less consistent on whether a HIE applies to mental health outcomes, particularly given the heterogeneity in country of origin, time of migration, and legal status (Alegría et al., 2017; Liang & Zhou, 2016).

### 1.2 A Healthy Immigrant Effect for Mental Health?

While the protective factors underlying the HIE may continue to explain immigrants’ better physical health, the literature is less consistent on whether this protection extends to mental health outcomes. Self-reported health status has been consistently associated with depression, where individuals with fair/poor health are also likely to experience depression (Badawi et al., 2013; Ul-Haq et al., 2014; Williams et al., 2017). While the HIE may be assumed to apply to mental health outcomes based on immigrants’ better self-reported health status, immigrants who self-report fair/poor health appear to have even stronger odds of depression than their US-born counterparts (Ormiston et al., 2024). Further, evidence among immigrants in Canada over 2003-2012 suggests steep declines in mental health status, defined as a rise in mood and/or anxiety disorders, both within and across immigrant cohorts (Mason et al., 2024).

Mental health status represents an immediate downstream correlate of psychosocial stress. While difficult migratory journeys are frequently cited as a major source of psychosocial stress, many immigrants develop depression, anxiety, and somatic disorders related to stresses suffered after arrival (Alegría et al., 2017; Bas-Sarmiento et al., 2017). Pervasive mental health issues have been linked to acculturative stress, including language discrimination, guilt for leaving behind family and friends in countries of origin, and fear of utilizing health services, especially among Hispanic/Latino immigrants (Alegría et al., 2017; Hooker et al., 2019; Verdaguer et al., 2023). Further research has demonstrated pervasive psychological distress among immigrants from Central and Latin America, even after naturalization, with demographic characteristics, socioeconomic factors, and time to citizenship providing little explanation for such mental health disparities (Sohn & Bacong, 2021a). Data on immigrants in California also shows rising rates of serious psychological distress, especially among recent arrivals between 2015 and 2021 and non-citizens with and without permanent residence (Padilla-Frausto et al., 2023). Overall, this evidence suggests that the presence and persistence of a HIE in mental health continues to be empirically contested in both magnitude and mechanisms, particularly those related to poverty and exclusion from formal labor markets and the public safety net (Alegría et al., 2017; Castañeda et al., 2015).

### 1.3 Immigrant Access to the Social Safety Net

A well-studied determinant of immigrant mental health is access to healthcare and mental health treatment. National data reveals that first-generation immigrants are over 30% less likely to utilize mental health care for both mood and anxiety disorders than non-immigrants, with even lower levels among immigrants from African and Latino backgrounds (Bauldry & Szaflarski, 2017). These patterns of mental health care disparities have been consistent across the literature, with structural barriers like lack of health insurance, high cost of care, and language barriers cited as key explanations (Derr, 2016).

An understudied area of research relates to how access to social safety net programming may shape mental health outcomes among immigrants. Robust access to the safety net, including Medicaid, cash, and food assistance, can improve mental health status through reducing poverty, financial strain, and psychosocial stress; improving access to mental healthcare; and nurturing feelings of belonging and trust (Baicker et al., 2013; Kovski et al., 2023; McKernan et al., 2021; Schmidt et al., 2016). However, with immigration status being a key social determinant of health, shaping the social, economic, and health structures within which a person lives (Castañeda et al., 2015), systematic exclusion of immigrants from the safety net stands to deprive them from these health benefits (Bitler & Hoynes, 2011). While immigrant poverty remains sorely understudied (Brady et al., 2025), existing evidence consistently reveals economic challenges rooted in immigration status, access to social programs, and other systemic barriers among foreign-born US residents. For instance, foreign-born individuals often face higher poverty rates due to language barriers, limited recognition of foreign credentials, and employment in low-wage industries (Caidi et al., 2014; Immigration Research Initiative, 2023; Pandey et al., 2021; Vijaya, 2020).

The US social safety net comprises a group of means-tested programs intended to help low-income individuals, families, and children mitigate circumstances and consequences of material hardship. Key programs include Medicaid, cash welfare through Temporary Assistance for Needy Families (TANF), and the Supplemental Nutrition Assistance Program (SNAP) (Bitler & Hoynes, 2011). Medicaid, jointly financed by the federal and state governments and perhaps the largest anti-poverty program in the US, covers over 75 million people nationwide, reducing financial strain, improving mental health, reducing mortality, and lifting low-income families and children out of poverty (Baicker et al., 2013; Hu et al., 2018; Remler et al., 2017; Sommers et al., 2012). The TANF program was implemented to provide cash assistance for very low-income families, with substantial control by state governments which determine benefits, eligibility rules, and work requirements (Bitler & Hoynes, 2011; Davis et al., 2024). SNAP supplements food and grocery budgets for low-income families, providing an average monthly benefit of just under $200 per person for over 42 million low-income Americans and protecting over 1.5 million children and 2.2 million adults from falling into poverty (Bitler & Hoynes, 2011; Meyer & Wu, 2018; Shrider, 2024; USDA, 2025). Basic eligibility for safety-net benefits is determined using the federal poverty guidelines, which compare household income to a relevant threshold deemed necessary to cover basic needs. People whose income falls under the poverty thresholds are considered low income (Shrider, 2024; Wimer et al., 2026). Further programmatic and eligibility determinations, including those related to immigration status, are often made at the state level, resulting in substantial variation and many different benefit access levels (Watson & Goodman, 2024). Further, given a substantial administrative burden and difficulty navigating these complex systems, many eligible households, including immigrants, are effectively cut off from safety-net benefits (Herd & Moynihan, 2025; Rachidi & Randolph, 2025).

A 2022 survey by the Urban Institute found that immigrant families were 5% more likely to report food insecurity, 5% more likely to face problems paying their utilities, and 6.5% more likely to have problems paying rent or mortgage than the US-born (Bernstein et al., 2022). While the social safety net is designed to mitigate such challenges, most immigrants are not eligible.

Since the 1996 Personal Responsibility and Work Opportunity Reconciliation Act (PRWORA), only immigrants classified as lawful permanent residents, refugees, humanitarian parolees, temporarily protected status holders, and some other limited groups are considered “qualified” for access to safety-net benefits often with a five-year waiting period; all other immigrants, including temporary and undocumented, are “not qualified” and hence excluded (Bitler & Hoynes, 2011). While a fairly limited literature exists on the impacts of safety-net exclusion on immigrants’ mental health, studies of the effects of immigrant inclusion in the safety net consistently show improvements in their mental health. For example, immigrant mothers and children have better mental health outcomes in states with more inclusive overall safety nets (Lutolli & Crosby, 2025). Expansions of Medicaid and local health insurance safety-net programs also show improvements in immigrants’ mental health, including diagnosis and care for mental illness (Rodriguez et al., 2024; Sabety et al., 2023). In states with expanded immigrant eligibility for SNAP and TANF, adults had reduced rates of major depressive episodes, serious mental illness, and suicidal ideation/death (Ormiston et al., 2024; Walker et al., 2023).

Evolution of individuals’ immigration status and the policy regimes under which they arrived and live shape their access to the social safety net and their health and wellbeing over the life course (Bacong & Đoàn, 2022; Lebrón et al., 2023). When the *Inadmissibility on Public Charge Grounds* rule, commonly referred to as the Public Charge rule, was issued on February 24, 2020 by the Trump Administration, it created a persistent chilling effect on immigrant enrollment in social safety net benefits, regardless of actual eligibility (Batalova et al., 2018; Bernstein et al., 2019, 2022; Katz & Chokshi, 2018). In 2021, about 20% of immigrants did not apply for noncash safety net benefits due to immigration concerns, such as being disqualified for a green card, fears of immigration enforcement and detention, uncertainty relating to eligibility, or fear of providing personal details to government authorities (Bernstein et al., 2022). Ongoing anti-immigrant rhetoric and hostile enforcement (East et al., 2026), together with deeper institutionalized exclusion of immigrants from the safety net under the One Big Beautiful Bill Act of 2025 (Pillai, Artiga, et al., 2025; Pillai, Rao, et al., 2025; Schumacher et al., 2025), portend serious threats to immigrants’ mental health and wellbeing.

## 2. Objective

On this backdrop of anti-immigrant rhetoric and reality, we seek to assess the links between immigrants’ mental health outcomes and their access to Medicaid, cash assistance, and SNAP between 2000-2018, a recent period of political and economic upheavals and rising US migration. We ask the following specific research questions: (Q1) How do psychological distress levels vary among adult immigrants over the length of US residence, relative to their US-born counterparts? (Q2) To what extent does access to Medicaid, TANF, and SNAP account for such variation? And (Q3) How have these relationships changed over time as federal and state immigration-related safety net policies have evolved?

We hypothesize that (H1) psychological distress levels among immigrants will be lower than among the US-born and that gap will diminish as immigrants stay longer in the US. Additionally, (H2) participation in the safety net will be lower among immigrants, especially in the early years of US stay, and will predict their rising distress levels. Finally, (H3) safety net participation and severe psychological distress trends will mirror the broader policy landscape, with shifts coinciding with events like the passage of the Affordable Care Act or the Public Charge rule. Empirically verifying these hypotheses will help clarify the trajectories of immigrants’ mental health capital, update estimates of their social welfare participation, and contribute timely evidence on how exclusion may undermine immigrants’ mental health and wellbeing.

## 3. Methods

### 3.1 Data Source

We analyzed data from the National Health Interview Survey from 2000-2018 (Blewett et al, 2024) on 548,859 sample adults (18+) who reported their citizenship status and length of residence in the US and had data on Kessler’s 6-item psychological distress (K6) scale. Cases with incomplete data on study covariates (section *3.3. Measures*) were then identified. Within our included sample, 16.8% have missing (previous year’s) income/poverty data. Instead of dropping these participants, we included them by coding the poverty level variable as missing as it is an important variable and a predictor of safety net benefit receipt. Following necessary exclusions and recodes, our final sample included 540,912 individuals, comprised of 452,705 US-born citizens, 41,641 naturalized citizens, and 46,566 non-citizens (Table 1).

**Table 1.** Demographic characteristics by immigration status.

|  | US-Born | Naturalized | Non-Citizen | Overall |
|  | *452,705* | *41,641* | *46,566* | *540,912* |
|---|---|---|---|---|
| Female (%) | 55.02 | 55.45 | 49.69 | 54.7 |
| Age, Mean ± SD | 48.44 ± 18.47 | 50.94 ± 16.92 | 38.72 ± 13.72 | 47.98 ± 18.27 |
| Age group (%) |  |  |  |  |
| 18-24 | 10.88 | 4.91 | 12.54 | 10.59 |
| 25-34 | 17.15 | 13.71 | 32.64 | 17.93 |
| 35-44 | 16.63 | 20.54 | 26.81 | 17.56 |
| 45-54 | 17.27 | 20.33 | 14.75 | 17.31 |
| 55-64 | 15.94 | 16.26 | 7.19 | 15.39 |
| 65-74 | 11.7 | 13.6 | 3.99 | 11.33 |
| 75-84 | 7.63 | 7.99 | 1.62 | 7.26 |
| 85+ | 2.79 | 2.65 | 0.47 | 2.63 |
| Race/Ethnicity (%) |  |  |  |  |
| White Non-Hispanic | 78.26 | 30.09 | 13.81 | 70.87 |
| Black Non-Hispanic | 12.39 | 9.89 | 7.46 | 11.9 |
| Asian Non-Hispanic | 0.62 | 0.23 | 0.2 | 0.57 |
| American Indian/Alaskan Non-Hispanic | 1.02 | 25.17 | 19.85 | 3.86 |
| Other/Multiple Non-Hispanic | 1.42 | 1.05 | 0.19 | 1.32 |
| Hispanic/Latino | 6.29 | 33.56 | 58.5 | 11.49 |
| Low English Proficiency (%) | 0.75 | 17.79 | 42.45 | 4.6 |
| Marital Status (%) |  |  |  |  |
| Married | 44.24 | 56.09 | 55.37 | 45.76 |
| Separated | 2.6 | 3.51 | 4.73 | 2.8 |
| Divorced | 14.03 | 12.44 | 6.08 | 13.4 |
| Widowed | 9.99 | 9.63 | 3.18 | 9.52 |
| Living with partner | 5.64 | 3.23 | 6.13 | 5.51 |
| Never married | 23.5 | 15.1 | 24.5 | 23 |
| Family Size, Mean ± SD | 2.27 ± 1.35 | 2.62 ± 1.52 | 3.06 ± 1.78 | 2.34 ± 1.41 |
| *N* Children in household, Mean ± SD | 0.54 ± 0.99 | 0.68 ± 1.06 | 1.06 ± 1.29 | 0.58 ± 1.03 |
| Education (%) |  |  |  |  |
| High School Dropout | 11.97 | 18.29 | 38.82 | 14.13 |
| High School/GED Graduate | 27.65 | 20.4 | 20.43 | 26.7 |
| Some College | 31.98 | 25.05 | 15.62 | 30.46 |
| Bachelor's | 18.59 | 22.03 | 13.97 | 18.52 |
| Postgraduate/Professional | 9.81 | 14.22 | 11.16 | 10.19 |
| Employment (%) |  |  |  |  |
| Unemployed | 3.78 | 3.58 | 5.26 | 3.87 |
| Employed | 60.66 | 62.49 | 65.84 | 61.12 |
| Not in labor force | 35.55 | 33.93 | 28.91 | 35.01 |
| Occupational Category (%) |  |  |  |  |
| Management, Business, Science, and Arts | 30.83 | 30.72 | 21.94 | 30.29 |
| Service | 21.25 | 26.42 | 29.81 | 22.1 |
| Sales and Office | 25.87 | 20.97 | 13.73 | 24.82 |
| Natural Resources, Construction, and Maintenance | 8.49 | 7.63 | 17.81 | 8.98 |
| Production, Transportation, and Material Moving | 13.06 | 13.99 | 16.7 | 13.33 |
| Federal Poverty Level (FPL) |  |  |  |  |
| <100% FPL | 11.71 | 12.32 | 24.51 | 12.58 |
| 100-199% FPL | 15.27 | 17.43 | 25.73 | 16.09 |
| 200-299% FPL | 13.6 | 13.18 | 12.86 | 13.52 |
| 300-399% FPL | 11.14 | 10.21 | 7.16 | 10.82 |
| 400-499% FPL | 8.82 | 7.92 | 4.53 | 8.48 |
| 500%+ FPL | 22.45 | 21.82 | 10.27 | 21.61 |
| *Missing* | 17.03 | 17.11 | 14.94 | 16.9 |
| Uninsured (%) | 11.7 | 12.92 | 43.12 | 13.82 |
| Good Health Status (%) | 86.58 | 85.81 | 89.81 | 86.74 |
| Major Health Conditions (%) |  |  |  |  |
| Hypertension | 31.62 | 29.71 | 14.72 | 30.39 |
| Heart disease | 8.73 | 5.82 | 2.25 | 8.11 |
| Emphysema or COPD | 2.06 | 0.9 | 0.35 | 1.87 |
| Diabetes | 10.32 | 12.22 | 6.59 | 10.2 |
| Cancer | 9.75 | 5.95 | 1.64 | 8.97 |
| Asthma | 12.98 | 7.87 | 5.05 | 12.13 |
| *N* Conditions, Mean ± SD | 0.79 ± 1.08 | 0.67 ± 0.99 | 0.33 ± 0.7 | 0.75 ± 1.06 |
| Census Region (%) |  |  |  |  |
| Northeast | 17.25 | 24.08 | 18.2 | 17.77 |
| North Central/Midwest | 26.18 | 12.28 | 12.25 | 24.34 |
| South | 37.45 | 31.17 | 35.14 | 36.88 |
| West | 19.12 | 32.47 | 34.41 | 21 |

*Source*: Authors’ analysis of data from the National Health Interview Survey, 2000-2018. All statistics adjusted for survey design.

### 3.2 Theoretical Framework

Several important theories underpin this work, with our study hypotheses grounded in a set of related assumptions. As articulated in the introduction, the HIE posits that immigrants are, on average, healthier than native-born populations at the time of arrival due in part due to positive self-selection (Abraído-Lanza et al., 2005; Anderson et al., 2004; Antecol & Bedard, 2006; Singh & Miller, 2004). However, evidence suggests that the initial advantage may erode over time due to cumulative exposure to social and structural stressors and acculturation (Abraído-Lanza et al., 2005; Antecol & Bedard, 2006). The acculturation theory posits that immigrant health, behavior, and support networks are likely to change as they adapt to new societal norms in their host country (Abraído-Lanza et al., 2006; Berry, 1997; Lara et al., 2005). These changes may be beneficial, such as gaining access to health care, or detrimental, such as exposure to and adoption of unhealthy behaviors with regards to diet, alcohol consumption, and sleep and work habits, leading to a rise in clinical conditions and changes in mental health status among immigrants relative to their US-born counterparts. Further, from a Social Determinants of Health perspective, immigrants’ health is shaped by social, economic, and structural conditions which go beyond individual choices, including policy environments, neighborhood context, housing stability, employment opportunity, education, income, and exposure to racism and discrimination (Link & Phelan, 1995; Marmot & Wilkinson, 2005; World Health Organization, 2008). This perspective asserts that power imbalances by social position result in structural disadvantage, leading to group differences. These ideas have guided our empirical measures and statistical modeling strategy, as we explain below.

### 3.3. Measures

We measure immigration as a marker of social position and determinant of potential access to social safety-net programs (Castañeda et al., 2015; World Bank, 2023). We classified citizenship status into US-born citizens, naturalized citizens (i.e., citizens at the time of the survey but not born in the US), and non-citizens (i.e., foreign-born non-citizens). Non-citizens include legal permanent residents, refugees and other humanitarian immigrants, temporary visa holders, and all other residual (incl. undocumented) groups. Secondary immigration-related measures included region of birth and years since US arrival, grouped in five-year increments from 1-5 years to more than 15 years. These variables help control for differences across citizenship groups and for charting immigrants’ outcomes over the course of their US residence.

We measure receipt of Medicaid, SNAP, and cash assistance as binary variables. Our primary outcome is serious psychological distress (SPD) in the last 30 days, defined as having a K6 score ≥ 13, an immediate correlate of meeting diagnostic criteria of serious mental illness and requiring mental healthcare utilization (Kessler et al., 2003; Prochaska et al., 2016). We also analyzed continuous K6 scores as a secondary outcome.

We further identified key covariates that could account for systematic differences between immigrants and the US-born in SPD and safety-net receipt, including key demographic and health factors. Demographic covariates include age, gender, marital status, race/ethnicity, family size/composition, Census region, educational attainment, employment status, occupation, last year’s total household income as percent of the federal poverty level, and limited English proficiency (whether survey was completed in a language other than English). Health covariates include major chronic conditions, which are self-reported by NHIS participants if they had ever been “told” by a health professional. These include diabetes, cancer, asthma, hypertension, stroke, angina, heart attack, or coronary heart disease. Given their “ever-told” basis, these conditions are likely to precede and confound the associations of immigrant status with SPD and safety-net receipt, all of which are measured at the time of survey.

### 3.4 Statistical Modeling

In a series of linear probability models, we estimated the associations between immigration status and SPD, accounting for key demographic and chronic disease confounders. *Model 1* is the basic regression linking each outcome to immigration status, controlling for calendar year fixed effects. *Model 2* adds demographic covariates; *Model 3* further adds chronic condition variables. While some of these demographic (e.g., employment, income) covariates might have been driven by *prior* immigration status, they likely confound the association of immigration status and SPD, both measured *at the time of the survey*. Acknowledging this temporal ambiguity and potential endogeneity, we view Model 3 as providing conservative estimates of the association between immigration status and mental health and therefore as our preferred specification for testing our hypotheses. Finally, *Model 4*, for immigrant groups only, further adds immigration-related controls, including region of birth and time since US arrival.

Next, once again using Model 3 specification (controlling for demographics and chronic conditions), we estimated the associations between immigration status and binary receipt of Medicaid, SNAP, and cash assistance. Likewise, to assess temporal variations in SPD and safety-net receipt levels, we then estimated two logit models and recovered adjusted predictive margins of these outcomes by immigration status: one model interacted immigration status with calendar years and the other model interacted immigration status with years of US residence, comparing outcome levels for each immigrant group over the five-year intervals of living in the US, relative to the reference level among their US-born counterparts. We plotted these adjusted margins to provide visual assessment of our hypotheses of temporal changes in access to the safety net and mental health outcomes. We performed all statistical analyses in Stata SE 18 (StataCorp, College Station, Texas). All models account for the NHIS complex survey design.

The final piece of our analysis attempts to explicitly assess the degree to which safety net participation (M) may explain variation in distress (Y) by immigration status. Mediation analysis provides a natural toolbox to assess this mechanistic role (Huber, 2019; MacKinnon et al, 2007; Nguyen et al, 2021; VanderWeele, 2016). However, among several other things, mediation requires correctly identifying the M-Y causal effect—i.e., effects of safety-net benefits on SPD, a well-known challenge in mediation analysis with observational data (Kwon & Roth, 2026).

Although quasi-experimental evidence shows Medicaid *reducing* distress (e.g., Baicker et al., 2013), it will always be associated with *more* distress in observational data given unobservable systematic differences between Medicaid recipients and non-recipients, yielding mediation estimates in the wrong direction.

To circumvent this limitation, we perform a ‘back-of-the-envelope’ mediation analysis, combining the quasi-experimental estimates of the effects of safety-net participation on SPD from the literature (Baicker et al., 2013; McMorrow et al., 2017; Oddo & Mabli, 2015; Schmidt et al., 2021), together with our estimated associations of immigration status with SPD and with safety-net benefit receipt, following standard product-method mediation formulas (VanderWeele, 2016). This calculation estimates the proportions of the immigrant-US-born gaps in SPD that are accounted for by the gaps in safety-net benefit receipt, as detailed in Supplemental Table A.2.

## 4. Results

### 4.1 Observed Characteristics

**Table 1** presents the observed characteristics (N = 540,912) of our sample by immigration status. The majority are US-born citizens (83.7%). Naturalized citizens comprise 7.7% of the sample, most of whom (84.9%) lived in the US for 15 years or more. Non-citizens represent 8.6% of the sample, 35.8% of whom lived in the US for 15 years or more. While non-citizens were on average younger than the US-born (38.7 v. 48.4 years old, respectively), naturalized citizens were slightly older (50.1). Non-citizens had the highest levels of poverty (24.5%), uninsurance (43.1%), and high-school education or less (59.2%), but better health status and fewer chronic conditions. Most non-citizens were Hispanic/Latino (58.5%) and 42.5% had limited English proficiency. Most non-citizens and naturalized citizens came from Mexico, Central America, and Southeast Asia (**Table 2**).

**Table 2.** Mental health and safety-net receipt by immigration status.

|  | US-Born | Naturalized | Non-Citizen | Overall |
|  | *452,705* | *41,641* | *46,566* | *540,912* |
|---|---|---|---|---|
| Years Residence in US (%) |  |  |  |  |
| Less than 1 year | 0 | 0.06 | 2.7 | 0.18 |
| 1-4 years | 0 | 0.84 | 21.32 | 1.48 |
| 5-9 years | 0 | 4.58 | 21.86 | 1.77 |
| 10-14 years | 0 | 9.61 | 18.35 | 1.87 |
| 15 years or more | 100 | 84.91 | 35.78 | 94.69 |
| Region of Birth (%) |  |  |  |  |
| United States | 100 | 0 | 0 | 86.25 |
| Mexico, Central/South America | 0 | 40.99 | 63.15 | 7.42 |
| Europe, Russia (& former USSR) | 0 | 23.53 | 9.91 | 2.22 |
| Africa | 0 | 4.68 | 4.49 | 0.6 |
| Middle East | 0 | 3.94 | 2.54 | 0.43 |
| Indian Subcontinent | 0 | 5.45 | 7.48 | 0.85 |
| Southeast Asia | 0 | 21.42 | 12.43 | 2.24 |
| Arrival Cohort (%) |  |  |  |  |
| US-Born | 100 | 0 | 0 | 86.83 |
| 1985 | 0 | 16.47 | 6.34 | 1.51 |
| 1990 | 0 | 21.6 | 12.34 | 2.24 |
| 1995 | 0 | 28.37 | 22.01 | 3.32 |
| 2000 | 0 | 28.52 | 30.35 | 3.87 |
| 2005 | 0 | 3.62 | 15.43 | 1.24 |
| 2010 | 0 | 1.23 | 9.07 | 0.67 |
| 2015 | 0 | 0.19 | 4.47 | 0.3 |
| Mental Health |  |  |  |  |
| K6 Score, Mean ± SD | 2.59 ± 3.93 | 2.28 ± 3.79 | 2.13 ± 3.67 | 2.54 ± 3.9 |
| K6 Score ≥ 13 (%) | 3.53 | 3.03 | 2.66 | 3.44 |
| Safety Net Receipt |  |  |  |  |
| Cash welfare (%) | 1.18 | 0.97 | 1.31 | 1.17 |
| Months cash welfare, Mean ± SD | 0.12 ± 1.83 | 0.1 ± 1.65 | 0.14 ± 2.13 | 0.12 ± 1.84 |
| Medicaid (%) | 8.2 | 11.86 | 10.55 | 8.59 |
| SNAP/Food Stamps (%) | 9.62 | 9.54 | 13.86 | 9.88 |

*Source*: Authors’ analysis of data from the National Health Interview Survey, 2000-2018. All statistics adjusted for survey design.

Considering mental health, non-citizens had lower levels of SPD than both naturalized citizens and the US-born (2.7 vs. 3.0 and 3.5, respectively) (**Table 2**). Observed safety-net benefit recipiency rates were also higher among non-citizens than the US-born, particularly for Medicaid (10.6 v. 8.2%) and SNAP (13.9 vs. 9.6%). Naturalized citizens were also more likely to receive Medicaid than the US-born.

### 4.2 Adjusted Psychological Distress Levels

Our adjusted models show consistently lower levels of SPD among non-citizens. In our preferred specification controlling for demographic and chronic health confounders, we estimate lower SPD probability by 1.2 percentage points (95% Confidence Interval (CI): −0.010, −0.014) among non-citizens relative to their US-born counterparts (**Table 3**, Column 3). This corresponds to about 34% lower probability of SPD relative to a baseline prevalence of 3.53% among the US-born (**Table 2**). Adjusted rates of SPD among non-citizens are also consistently lower than those over 2000-2018 (**Figure 1a**). This mental health ‘advantage’ slowly attenuates as non-citizens live in the US longer; by the time they have stayed 15+ years, their SPD levels become closer to US-born levels (**Figure 2**a). For naturalized citizens, the vast majority of whom lived in the US 15 years or longer, SPD levels are comparable to their US-born counterparts overall (**Table 3**), over time (**Figure 1a**), and over their years of residence in the US (**Figure 2a**). We observe similar adjusted patterns with the continuous K6 score as well across immigration groups (**Table 3**, Panel B). Relative to naturalized citizens, non-citizens also have lower distress levels; further control for region of birth and years of residence, the mechanism underlying this difference, diminishes it (**Table 3**, Column 6).

**Figure 1.**
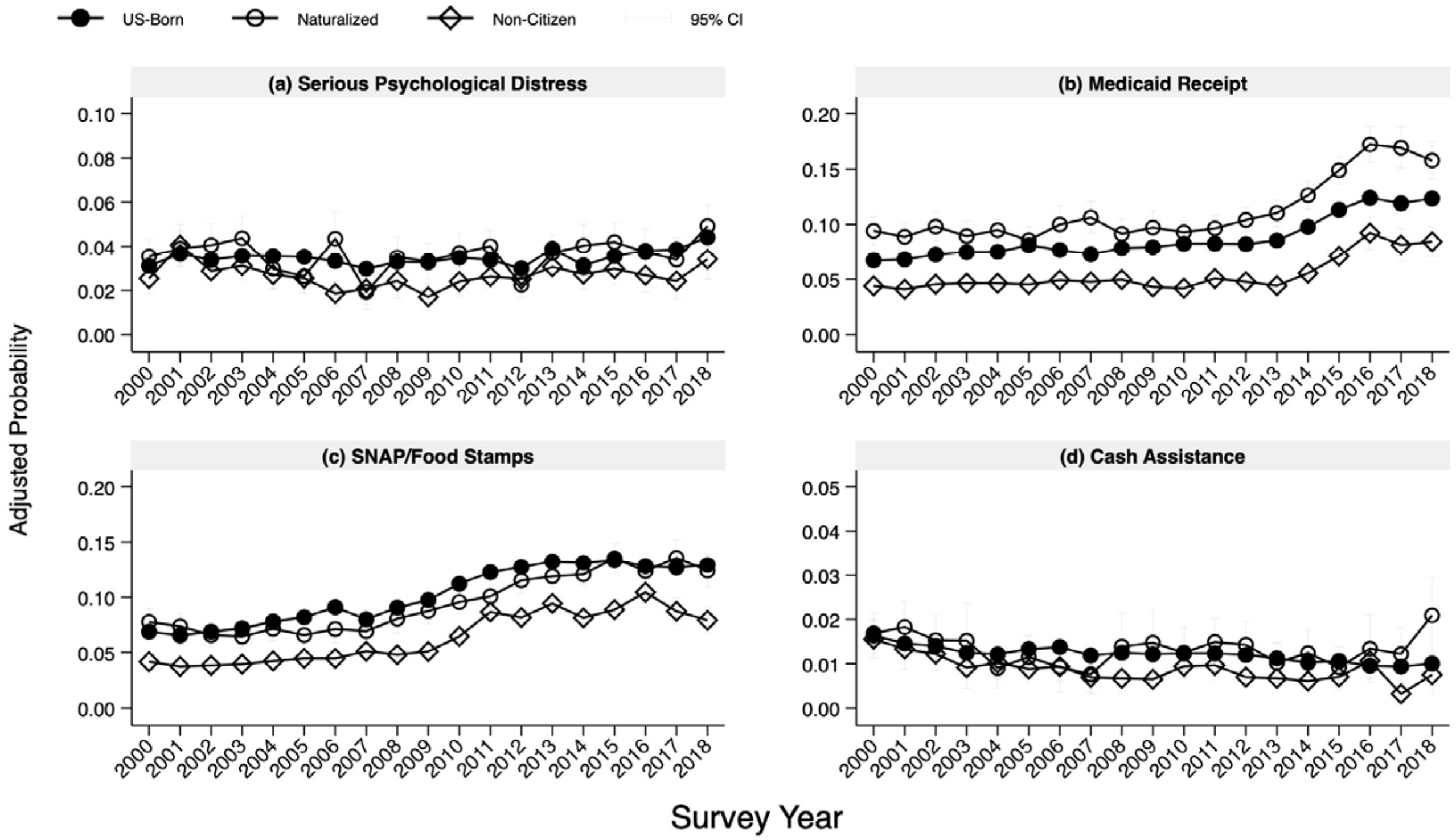
**Adjusted levels of psychological distress and safety-net benefit receipt across immigrant groups, 2000-2018**. All models are adjusted for survey year, demographics, and chronic conditions, and account for complex survey design.

**Figure 2.**
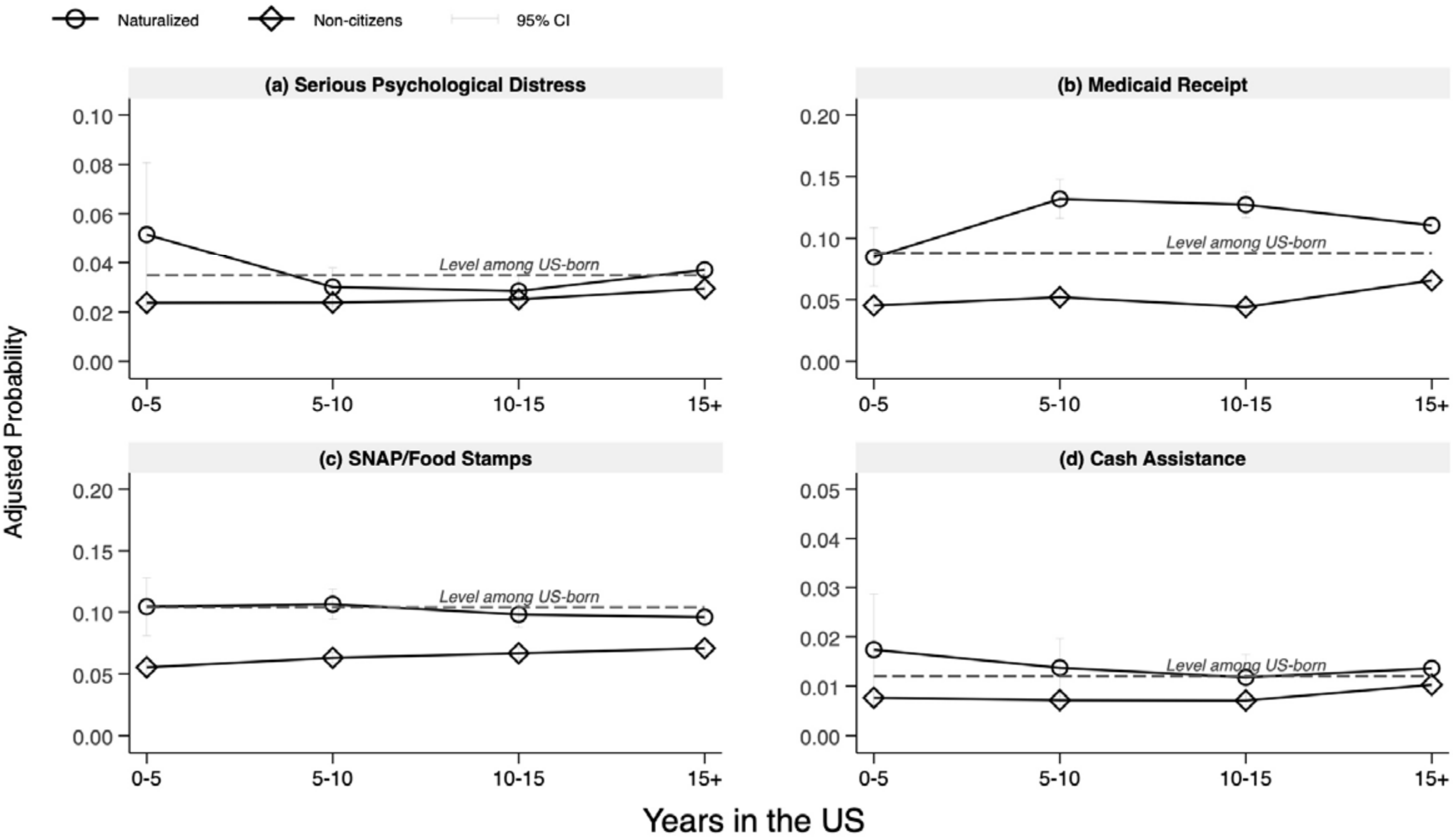
Adjusted rates of psychological distress and safety-net benefit receipt across immigrant groups by duration of US residence. All models are adjusted for survey year, demographics, and health conditions, and account for complex survey design. Dashed reference line represents rate among US-born citizens.

**Table 3.**
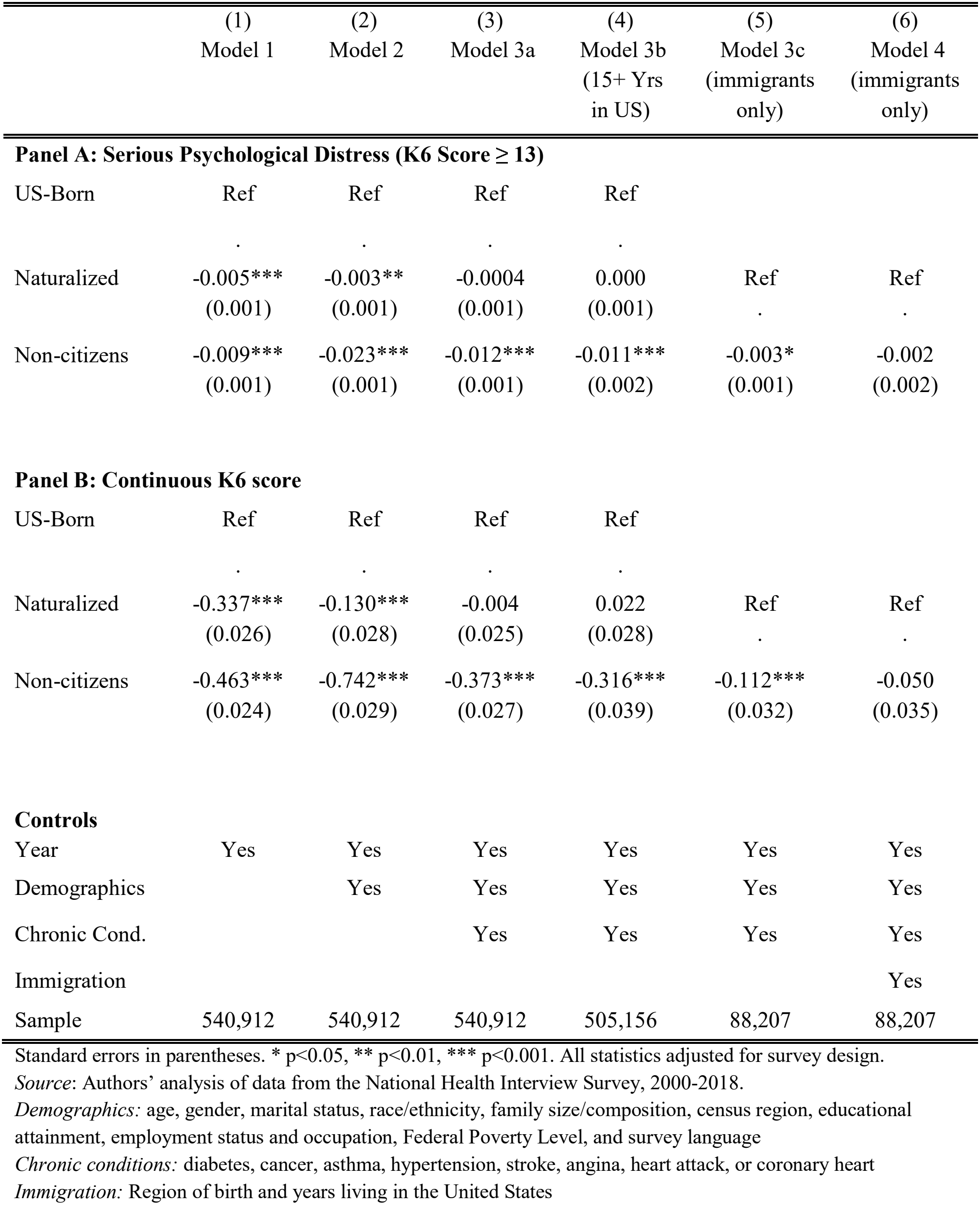
Associations of immigration status and psychological distress.

|  | (1) | (2) | (3) | (4) | (5) | (6) |
|  | Model 1 | Model 2 | Model 3a | Model 3b (15+ Yrs in US) | Model 3c (immigrants only) | Model 4 (immigrants only) |
|---|---|---|---|---|---|---|
| **Panel A: Serious Psychological Distress (K6 Score ≥ 13)** |  |  |  |  |  |  |
| US-Born | Ref | Ref | Ref | Ref |  |  |
|  | . | . | . | . |  |  |
| Naturalized | -0.005*** | -0.003** | -0.0004 | 0.000 | Ref | Ref |
|  | (0.001) | (0.001) | (0.001) | (0.001) | . | . |
| Non-citizens | -0.009*** | -0.023*** | -0.012*** | -0.011*** | -0.003* | -0.002 |
|  | (0.001) | (0.001) | (0.001) | (0.002) | (0.001) | (0.002) |
| **Panel B: Continuous K6 score** |  |  |  |  |  |  |
| US-Born | Ref | Ref | Ref | Ref |  |  |
|  | . | . | . | . |  |  |
| Naturalized | -0.337*** | -0.130*** | -0.004 | 0.022 | Ref | Ref |
|  | (0.026) | (0.028) | (0.025) | (0.028) | . | . |
| Non-citizens | -0.463*** | -0.742*** | -0.373*** | -0.316*** | -0.112*** | -0.050 |
|  | (0.024) | (0.029) | (0.027) | (0.039) | (0.032) | (0.035) |
| **Controls** |  |  |  |  |  |  |
| Year | Yes | Yes | Yes | Yes | Yes | Yes |
| Demographics |  | Yes | Yes | Yes | Yes | Yes |
| Chronic Cond. |  |  | Yes | Yes | Yes | Yes |
| Immigration |  |  |  |  |  | Yes |
| Sample | 540,912 | 540,912 | 540,912 | 505,156 | 88,207 | 88,207 |

Standard errors in parentheses. \* p<0.05, \*\* p<0.01, \*\*\* p<0.001. All statistics adjusted for survey design.
*Source*: Authors’ analysis of data from the National Health Interview Survey, 2000-2018.
*Demographics:* age, gender, marital status, race/ethnicity, family size/composition, census region, educational attainment, employment status and occupation, Federal Poverty Level, and survey language
*Chronic conditions:* diabetes, cancer, asthma, hypertension, stroke, angina, heart attack, or coronary heart
*Immigration:* Region of birth and years living in the United States

### 4.3 Adjusted Safety Net Recipiency

Contrary to observed data, our adjusted estimates reveal much lower recipiency of Medicaid, SNAP, and cash assistance among non-citizens. Specifically, non-citizens were 6.5 (CI: −6.0, - 7.0) and 6.1 (CI: −5.5, −6.7) percentage points less likely to have Medicaid and SNAP, respectively, relative to their US-born counterparts (**Table 4**, Panel A). These translate to about 79% and 63% lower rates of receipt in relative terms, respectively. These gaps in receipt are also relatively stable over time, including during recent periods of Medicaid and SNAP expansions (**Figure 1bc**).

**Table 4.** Adjusted associations of immigration status and safety net receipt.

|  | (1) | (2) | (3) |
|  | M3: Medicaid | M3: Cash | M3: SNAP |
|---|---|---|---|
| **Panel A: US-born or immigrant for any length of residence** |  |  |  |
| US-Born Citizens | Ref | Ref | Ref |
|  | . | . | . |
| Naturalized Citizens | 0.017*** | -0.001 | -0.018*** |
|  | (0.002) | (0.001) | (0.002) |
| Non-citizen | -0.065*** | -0.008*** | -0.061*** |
|  | (0.004) | (0.001) | (0.003) |
| Sample | 540,912 | 540,912 | 540,912 |
| **Panel B: US-born or 15+ Years in US** |  |  |  |
| US-Born Citizens | Ref | Ref | Ref |
|  | . | . | . |
| Naturalized Citizens | 0.012*** | -0.001 | -0.017*** |
|  | (0.002) | (0.001) | (0.002) |
| Non-citizen | -0.059*** | -0.006*** | -0.051*** |
|  | (0.004) | (0.001) | (0.003) |
| Sample | 504,276 | 504,276 | 504,276 |

Standard errors in parentheses. \* p<0.05, \*\* p<0.01, \*\*\* p<0.001. All statistics adjusted for survey design.
*Source*: Authors’ analysis of data from the National Health Interview Survey, 2000-2018.
All associations are adjusted for demographics and chronic conditions (Model 3 specification)

As they stay in the US longer, non-citizens’ recipiency rates slowly converge towards US-born levels, especially by the time they have stayed 15+ years (**Figure 2b-d**; Table 4 Panel B), as they gain greater program eligibility and enrollment. Naturalized citizens appear to have slightly higher levels of Medicaid but lower levels of SNAP receipt overall (**Figure 1**bc, **Figure 2bc**); nonetheless, earlier during their US tenure, their rates are similar to the US-born (**Figure 2bc**). In general, we find that both naturalized and non-citizens receive cash assistance at similar or slightly lower rates than the US-born.

### 4.4. Back-of-the-Envelope Mediation

Adjusting Model 3 estimates for receipt of Medicaid, SNAP, and cash assistance uniformly shows, as expected, worse SPD levels with receipt of these benefits (Supplemental Table A.1, Columns 4-6), supporting our decision to take an alternative mediation approach. Taking the immigrant-US-born gaps in SPD and benefit receipt together with the published quasi-experimental effects of these benefits on SPD, our back-of-the envelope results (Supplemental Table A.2) suggest likely negative impacts on non-citizens’ mental health.

Specifically, we estimate greater distress due to lower receipt of Medicaid and SNAP (Suppl. Table A.2, Panel D Indirect Effects), representing 25% and 16%, respectively, of the ‘total effect’ of immigration status on SPD. In other words, if non-citizens had Medicaid receipt rates equal to their US-born counterparts, their relative distress level would have been (further) lower by ∼25%. Likewise, lower SNAP receipt accounts for ∼16% of non-citizens’ distress relative to their US-born counterparts. Mediation estimates for cash assistance are virtually zero.

## 5. Discussion

We assessed the presence and persistence of gaps in mental health status, measured in terms of SPD using the K6 score, and access to social safety net benefits between immigrants and their US-born counterparts. Our analyses revealed three key findings. First, we find robust evidence of a persistent HIE in mental health, with non-citizens having lower SPD rates by 34% relative to the US-born over 2000-2018, although this mental health ‘advantage’ slowly diminishes over time. This is consistent with the broader literature on the HIE and our findings provide confirmatory evidence in the case of mental health. Second, we find much lower receipt rates for safety net benefits, especially Medicaid (79% lower) and SNAP (63% lower) among non-citizens than US-born counterparts, once we adjust for key demographic and economic predictors of eligibility and health conditions predictive of need. This is contrary to observed data, which often appears in published reports without adjustment, but is consistent with the eligibility restrictions instituted under federal and most state policy. For example, among non-citizens, mainly adult legal permanent residents (LPRs) who have been in the US for 5+ years qualify for Medicaid; fewer than 10 states allow adult LPRs to access Medicaid or SNAP with under 5 years of residence (Bernstein et al., 2019, 2022). More states, however, have more generous eligibility policies for children (our study focuses on adults).

Facing such eligibility restrictions for years and lacking full access to jobs with benefits and protections, while negotiating acculturative, economic, bureaucratic, and psychosocial stressors of the immigration journey, non-citizens experience rising SPD as we observe around their 15+ years in the US. It is possible that facing these stressors and having worse mental health might precipitate greater poverty, thereby making non-citizens eligible for safety net programs as they stay longer. Our models partially rule this out by adjusting for labor market participation and poverty status.

Third, we attempt to quantify the degree to which immigrants’ lower access to safety-net benefits affects their mental health. Integrating our estimates of immigration associations with SPD and receipt of safety-net benefits, together with quasi-experimental effects of these benefits on SPD, we find evidence that non-citizens’ lower access to Medicaid and SNAP accounts for 25% and 16% of their SPD levels relative to their US-born counterparts. These patterns are examples of statistical suppression or inconsistent mediation, where the direct and indirect effects have opposite signs (MacKinnon et al., 2000, 2007). In our study, we find a larger SPD gap once we adjust for non-citizens’ lower receipt levels. In other words, lower access to Medicaid and SNAP undercuts non-citizens’ mental health capital by 25% and 16% respectively and may explain the convergence of their SPD levels towards the US-born with longer US residence. Inconsistent mediation is also observed in other mechanistic studies of immigrant health, such as those linking acculturation with drinking, depression, and dementia (Mills & Caetano, 2012; Needham et al., 2018; Nianogo et al., 2024). Our results underscore caution in studying the mechanistic role of social safety net programs whose recipients may be systematically different from non-recipients beyond what observable confounders can account for (Sohn & Bacong, 2021b). Even though our models adjusted for relevant predictors of eligibility and need, we continued to see greater distress among benefit recipients. Even more robust randomized interventional mediation analogs (e.g., Miles, 2023) would still hinge on the correct sign of these effects to provide meaningful measures of indirect effects.

Our findings should be understood in light of a few key limitations. First, while the K6 scale is a validated instrument, it is possible that its items might perform differently across immigrant groups, especially by language and culture, which may introduce differential misclassification of SPD status by immigration status. Adjustment for race/ethnicity, language, and education should temper this concern to the degree that such variables operate similarly across immigration groups. Second, under-reporting and misreporting of public benefit receipt is well known in survey data, especially among immigrants due to fear of immigration enforcement or loss of immigration benefits. Our analysis might thus underestimate levels of access to these benefits among non-citizens. Third, our analyses rely on cross-sectional comparisons among population subgroups by immigration status and years of US residence, subject to compositional change over time. While we control for potential compositional confounders (demographics and socioeconomic variables), the NHIS does not offer longitudinal data within which to observe within-person changes in mental health status or safety net participation. Finally, our back-of-the-envelope mediation calculations assume homogeneity in the effects of benefit receipt on distress across immigrants and the US-born. This reflects the absence of evidence on immigrant-specific effects of these benefits without which we could not generate immigrant group-specific estimates of indirect effects and mediated proportions. Due to the dearth of evidence on the mental health effects of TANF receipt, we calculated the indirect effect based on evidence among a sample of single mothers (Schmidt et al., 2021), extending it to our sample.

## 6. Conclusion

In this study, we find consistent evidence of lower psychological distress among non-citizen immigrants in the US relative to the US-born. This mental health ‘advantage’ appears to diminish as non-citizens live longer in the US—a pattern we also see among naturalized citizens most of whom have lived in the US for 15+ years. Contrary to observed data, we also find lower receipt rates of safety-net benefits among non-citizens, once we adjust for predictors of eligibility and need, particularly for Medicaid and SNAP. In the current US political climate, anti-immigrant rhetoric and policies are driving fundamental changes to immigration and welfare systems. Our findings show that such exclusion will further undermine immigrants’ mental health, erode their health capital, and lead to rising distress as they continue to live and contribute to the US society.

## Generative AI Disclosure

No artificial intelligence tools were used to generate any content in this paper

## CRediT statement

***Hobbs***: Conceptualization, formal analysis, investigation, methodology, validation, visualization, writing— original draft, review, and editing; ***Hussein***: Conceptualization, data curation, formal analysis, investigation, methodology, project administration, software, supervision, validation, visualization, writing— original draft, review, and editing.

## Data Availability

All data produced in the present study are available upon reasonable request to the corresponding author

https://www.ipums.org/projects/ipums-health-surveys/d070.V7.4

## Appendix

**Table A.1.**
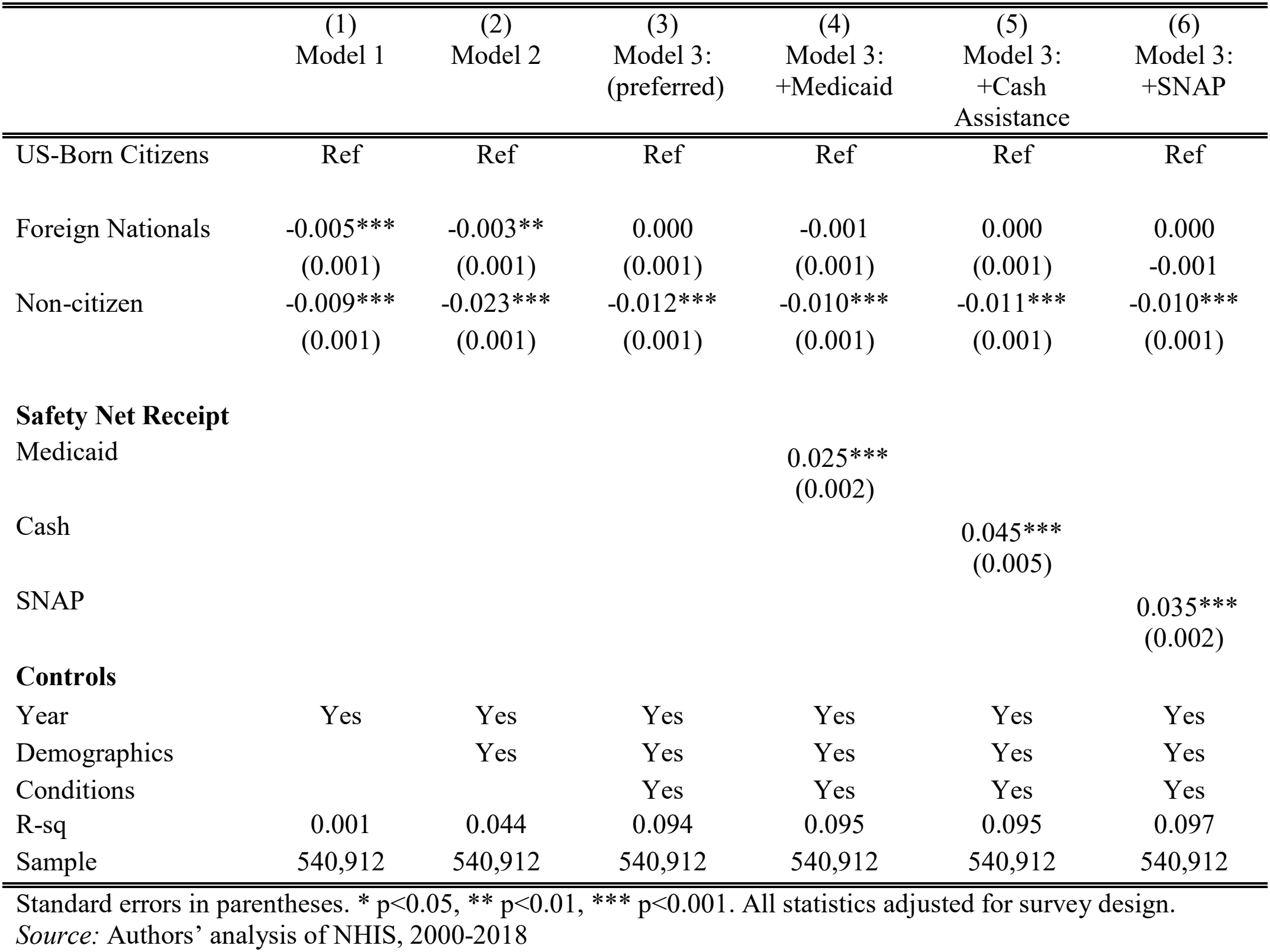
(Expanded Table 3) Associations of immigration status and safety net receipt with psych distress (K6>=13)

**Table A.2.** Calculated mediating effects of immigration status on severe psychological distress (SPD) through safety net receipt.

|  | SPD | Medicaid | SNAP | TANF |
|---|---|---|---|---|
| **Panel A:** | I → Y (‘Total Effect’, estimated, Table 3, Column 3) |  |  |  |
|  | *percentage point diff in SPD with respect to (wrt) US-born* |  |  |  |
| Naturalized | -0.0004 |  |  |  |
| Non-Citizen | -0.012 |  |  |  |
| **Panel B:** | I → M (estimated, Table 4, Panel A) |  |  |  |
|  | *percentage point diff in benefit receipt wrt. US-born* |  |  |  |
| Naturalized |  | 0.017 | -0.018 | -0.001 |
| Non-Citizen |  | -0.065 | -0.061 | -0.008 |
| **Panel C:** | M → Y (quasi-experimental literature) |  |  |  |
|  | *percentage point diff in SPD wrt. controls (non-recipients)* |  |  |  |
| Medicaid* | -0.046 |  |  |  |
| SNAP^ | -0.032 |  |  |  |
| TANF<sup>†</sup> | -0.0005 |  |  |  |
| **Panel D** | I → M → Y (Indirect Effect, calculated: [I → M] x [M → Y]) |  |  |  |
|  | *percentage point diff in SPD mediated through benefit receipt, wrt. US-born* |  |  |  |
| Naturalized |  | -0.0008 | 0.0006 | 0.0000005 |
| Non-Citizen |  | 0.003 | 0.002 | 0.000004 |
| **Panel E** | I → Y (Direct Effect, calculated: Total Effect – Indirect Effect) |  |  |  |
|  | *percentage point diff in SPD NOT mediated through benefit receipt, wrt. US-born* |  |  |  |
| Naturalized |  | 0.0004 | -0.001 | -0.0004 |
| Non-Citizen |  | -0.015 | -0.014 | -0.012 |
| **Panel F** | Proportion Mediated (Indirect Effect/Total Effect) |  |  |  |
|  | *proportion of total effect explained by differences in benefit receipt* |  |  |  |
| Naturalized |  | 195% | -145% | 0% |
| Non-Citizen |  | **-25%** | **-16%** | **-0.03%** |

*Source:* Authors’ calculation
*Sources for Quasi-experimental Effects of Safety-Net Benefits on SPD*:
\* Baicker K, Taubman SL, Allen HL, Bernstein M, Gruber JH, Newhouse JP, Schneider EC, Wright BJ, Zaslavsky AM, Finkelstein AN; Oregon Health Study Group. *The Oregon experiment--effects of Medicaid on clinical outcomes*. N Engl J Med. 2013 May 2;368(18):1713-22. doi: 10.1056/NEJMsa1212321. PMID: 23635051; PMCID: PMC3701298.
\* Baicker, K., Allen, H.L., Wright, B.J., Taubman, S.L. And Finkelstein, A.N. (2018), *The Effect of Medicaid on Management of Depression: Evidence From the Oregon Health Insurance Experiment*. The Milbank Quarterly, 96: 29-56. https://doi.org/10.1111/1468-0009.12311
\* McMorrow S, Gates JA, Long SK, Kenney GM. *Medicaid Expansion Increased Coverage, Improved Affordability, And Reduced Psychological Distress For Low-Income Parents*. Health Aff (Millwood). 2017 May 1;36(5):808-818. doi: 10.1377/hlthaff.2016.1650. PMID: 28461346.
^ Oddo VM, Mabli J. *Association of participation in the supplemental nutrition assistance program and psychological distress*. Am J Public Health. 2015 Jun;105(6):e30-5. doi: 10.2105/AJPH.2014.302480. Epub 2015 Apr 16. PMID: 25880949; PMCID: PMC4431109.
^ <sup>†</sup> Schmidt, Lucie and Shore-Sheppard, Lara Dawn and Watson, Tara Elizabeth, *The Effect of Safety Net Generosity on Maternal Mental Health and Risky Health Behaviors* (September 2021). NBER Working Paper No. w29258, Available at SSRN: https://ssrn.com/abstract=3926939

